# A gene-first approach to identify missed rare disease diagnoses in the 100,000 Genomes Project

**DOI:** 10.64898/2026.12.02.26369472

**Authors:** Guo Cheng, Iman Nazari, Jaya Thomas, James J Ashton, Lynn Win, Mimoza Hoti, Matthew Mort, Jane Gibson, Sarah Ennis

## Abstract

Most rare disease patients remain undiagnosed after genome sequencing, partly because analysis starts from clinical phenotypes that are often incomplete. We evaluated a gene-first approach that ranks individuals within each gene by pathogenicity burden in cohort. GenePy scores were computed for 26,402 genes in 78,216 participants of the 100,000 Genomes Project. Probands ranked in the cohort-wide top 10 for a gene were assessed for phenotype match, followed by variants classification under ACMG/AMP guidelines. In 4,302 solved cases, GenePy ranking alone recovered the causative gene in 31.9%, rising to 80.2% when the gene also matched the phenotype. Among 21,733 unsolved probands, 2,548 had a high-ranking GenePy score of a gene matching the clinical phenotype. Of these, 288 families (325 affected individuals) carried pathogenic or likely pathogenic variants for clinical evaluation, with 96 of the diagnostic genes (33.3%) fell outside candidates selected by phenotype-driven diagnostic pipeline. Nearly half (46.9%) of the diagnostic cases were based on novel variants in a gene identified via GenePy followed by phenotype matching. The study demonstrates that a gene-first approach complements phenotype-informed analysis and offers a scalable route to recovering missed rare disease diagnoses.

## INTRODUCTION

Rare diseases collectively affect approximately 350 million people worldwide, with an estimated 6,000-8,000 distinct rare diseases described [1]. Despite the implementation of whole genome sequencing (WGS) in clinical diagnostics, ∼70% of rare disease patients remain without a molecular diagnosis[1, 2]. This diagnostic gap reflects incomplete knowledge of disease-causing genes, the challenges of variant interpretation, and limited standardised clinical phenotyping.

Traditional approaches to genetic diagnosis are phenotype-driven, and a clinician identifies candidate genes based on the patient’s features and interrogates variants within those genes[3]. Although this approach has been highly successful and has generated extensive reference resources of disease-causing genes and pathogenic variants, such as PanelApp and OMIM[4, 5], it is limited in dealing with phenotypic heterogeneity, incomplete penetrance, and the difficulty of validating novel genes with limited cases[3]. It is also inherently constrained by existing knowledge of variant pathogenicity and disease biology and can systematically miss diagnostic genes operating through unexpected pathways or novel mechanisms. Furthermore, the predominantly manual and sequential nature of variant-level review can be slow and resource-intensive, limiting the scale at which re-analysis of large unsolved cohorts can be undertaken[3].

The advent of exome and genome sequencing has enabled unbiased variant detection across the entire genome, however, interpreting the tens of thousands of rare variants present in each individual genome remains profoundly challenging[6]. Distinguishing causal variants from the background of benign rare variation is difficult. This interpretive challenge is particularly acute for phenotypes that do not fit neatly into established disease categories, and for variants with uncertain functional effects that fall into the “variant of uncertain significance” classification[3, 7].

These converging challenges underscore the urgent need for systematic approaches that utilise large cohorts to identify genes and variants across multiple unrelated patients. Such approaches should apply unbiased computational prioritisation rather than relying solely on prior biological hypotheses, and should integrate multiple evidence streams, from computational prediction of pathogenicity to phenotypic correlation.

The 100,000 Genomes Project, initiated by Genomics England, represents one of the largest national rare disease sequencing efforts. In its pilot, around 25% of participants with rare disease received a molecular diagnosis[6]. With over 100,000 genomes sequenced from patients with rare diseases and cancer, this cohort provides unprecedented opportunities for gene discovery and diagnostic re-analysis. In contrast to the traditional phenotype-first enquiry, we applied a gene-first approach, rather than filtering variants against a candidate gene list, we quantified the function-informed pathogenicity burden of every gene in each individual and followed up individuals with extreme burden scores to identify possible diagnoses according to clinical guidelines[8–10].

GenePy is burden-based gene pathogenicity score that integrates mutational load, allele frequency and variant deleteriousness for all variants carried by an individual on a gene-by-gene basis, so that a single high-impact variant, compound heterozygosity, or several variants of moderate effect are captured in one per-gene metric[11]. Inclusion of variants in the calculation is based on CADD Phred score, for example, CADD phred>=20, a threshold to retain ∼90% of pathogenic variants in a gene. A high GenePy score therefore can arise from a single high impact variant or multiple qualified variants, so it can reflect the possibility of a gene hosting the disease-causing variant(s) for the individual. Building on a successful pilot candidate-gene analysis in the 100KGP cohort[12], and making no prior assumptions about variant class or mode of inheritance, this study aimed to (1) provide molecular diagnoses for previously unsolved cases by identifying pathogenic variants in known disease genes, and (2) validate a scalable gene-first framework for ongoing systematic diagnostic reanalysis of large rare disease cohorts.

## MATERIALS AND METHODS

### Genomics England Rare Disease Cohort

Participants were recruited to the 100,000 Genomes Project (100KGP) with written consent. De-identified data from the project are held in the secure Genomics England Research Environment (RE)[13].

We obtained access to the 100KGP data following governance training and through membership of the ‘Quantitative Methods, Machine Learning, and Functional Genomics’ research community (Project 1055). Access enabled the analysis of 78,216 whole germline genomes from affected and unaffected participants recruited to the project. Participants’ affection status, HPO terms, and diagnostic outcomes were extracted using the LabKey R package[14]. Cases were classified as 1). fully solved whereby diagnostic variants had been returned to the patient’s clinical team; 2). partially solved, where variants of uncertain significance (VUS) were identified pending further evaluation, or where the variant explained only part of the proband’s phenotype; 3). unsolved, where a negative diagnostic report had been issued, or of unknown status. We also considered cases that had potential diagnostic variants under review as potentially solved cases, irrespective of their recorded diagnostic status.

### Genomic data processing

Whole-genome sequencing was performed by Genomics England via the Illumina platform with ≥30× coverage, as previously described[6]. We accessed the aggregated variant call file (Agg2), jointly called using Illumina Strelka [15]. To reduce the computational cost, we focused on the consensus coding sequence (CCDS v26) regions, padded by 25 base pairs at both ends to include possible splice variants[16].

Data normalisation was conducted using bcftools (v1.21) for multiallelic variants, whereby multiple alternative alleles at the same locus were merged as one multi-allelic variant so that compound genotypes of two alternative alleles could be included in the evaluation[17]. This was conducted after genotype-based quality control (QC) where only genotypes with a minimum depth of 8, minimum genotyping quality of 20, and minimum allelic balance of 0.2 were included. For variant-based QC, a call rate >88% across the cohort was required to pass the filtration as recommended by previous benchmarking data [18].

Genomic variants passing QC were retained for GenePy scoring of a gene if they fell within the gene region, as defined by GENCODE (v46), or within 50 base pairs of either end[19]. Variant function was annotated with the Combined Annotation Dependent Depletion (CADD; v1.6) deleteriousness score, and only variants with a CADD PHRED-scaled score ≥20, corresponding to the top 1% of predicted deleterious variants genome-wide, were retained [20]. The scaled CADD score and minor allele frequency (MAF) as defined by gnomAD (v4.1) non-Finnish Europeans were gathered for each allele of each variant. Multi-allelic variants with up to 10 alternative alleles at any given locus in the cohort were incorporated into analyses. Annotated variants were aggregated for each gene to generate the GenePy score for each participant and each gene[11].

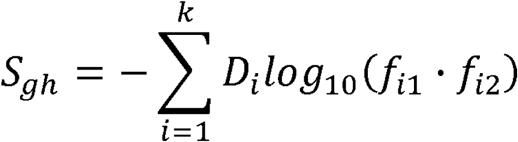

Where h=individual; g=gene; k=number of variants in the gene; i=locus; *D*=scaled CADD raw score; *f_i_*=allele frequency; *f_i_*_1=_frequency of allele 1 of the individual’s genotype; *f_i_*_2=_frequency of allele 2

The GenePy matrix was generated using a scalable implementation of the GenePy pipeline described previously[21, 22]. This computational process was conducted within the Genomics England Research Environment and the Lifebit platform on Amazon Web Services (Lifebit Biotech Ltd. Available at: https://aws.amazon.com/marketplace/seller-profile?id=seller-rvd2ghy6imx7u; Accessed June 2025-May 2026).

### Quantifying gene-level pathogenicity burden: GenePy score

GenePy scores were generated for all GENCODE v46 genes (n=26,402) across all 78,216 participants, producing a matrix of ∼2.06 billion individual gene-level scores[19]. The GenePy score for a given gene of a given individual integrates the pathogenic burden of all retained variants in that gene as described above. Of note, in addition to affected participants, the cohort included unaffected relatives of probands, who served as controls[6].

For each gene, participants were ranked by GenePy score, and the individuals with the 10 highest scores were selected for downstream analysis (Figure 1, Step 1). Where fewer than 10 GenePy scores >0 were observed in a gene, all non-zero scorers were included; and where ties at the tenth rank occurred, all tied participants were retained, so that more than ten individuals were selected for some genes although we removed genes where more than 100 individuals carried the top-10 score, this threshold is pragmatic rather than statistically derived, trading sensitivity for feasibility of downstream multidisciplinary review. Probands ranking among the top-10 scorers for any gene were then assessed for GenePy-phenotype correlation; as described below (Figure 1, Step 2).

**Figure 1.**
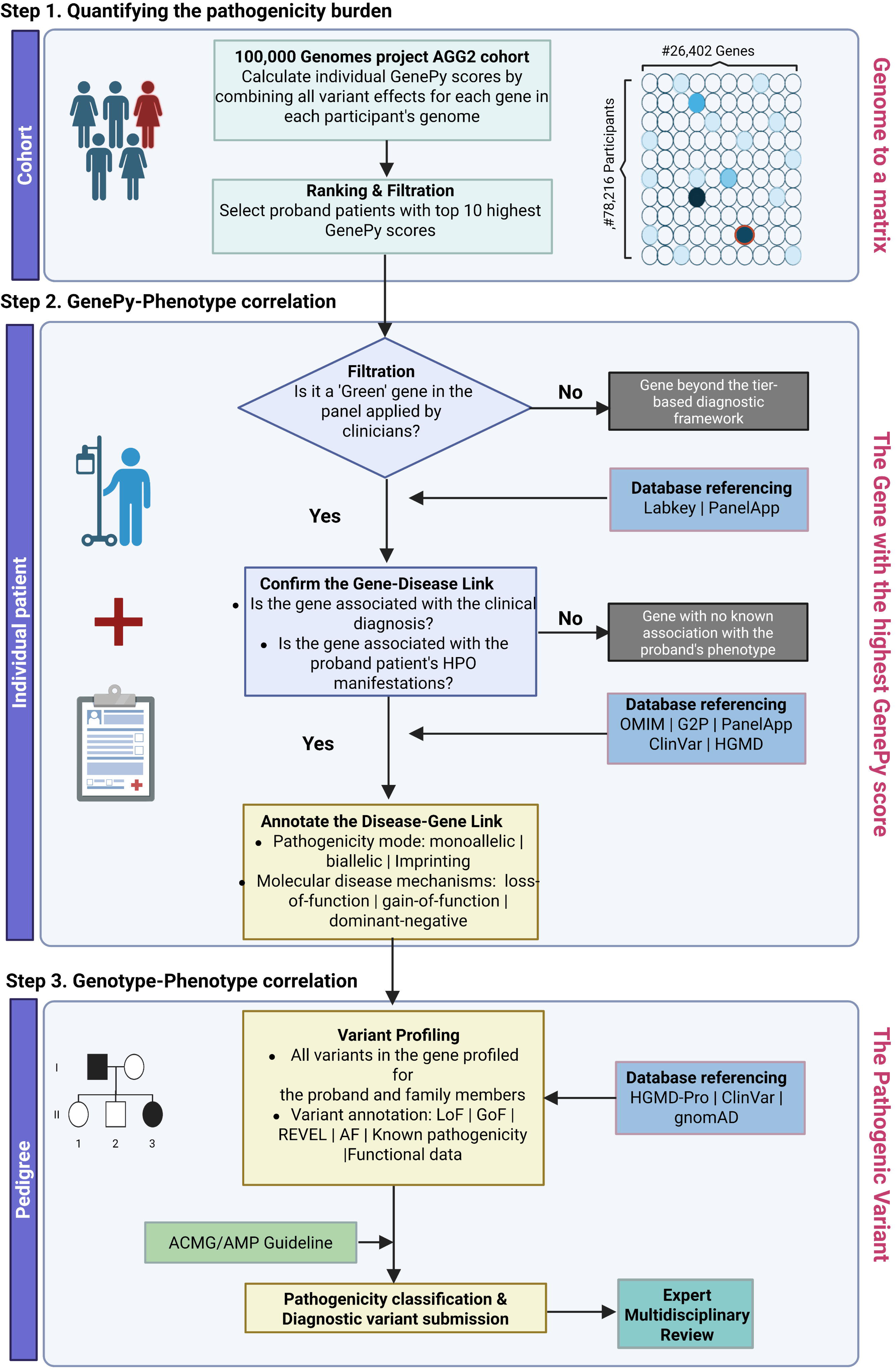
Workflow of the gene-first diagnostic approach, from cohort-level GenePy ranking to pedigree-level variant classification. The pipeline comprises three steps: Step 1). cohort-level GenePy scoring and top-10 proband selection per gene; Step 2) patient-level GenePy-phenotype correlation assessment using PanelApp, HPO terms, and clinical diagnosis; Step 3) pedigree-level variant pathogenicity classification and family segregation analysis following ACMG/AMP guidelines. Variants classified as pathogenic or likely pathogenic at Step 3 were then passed for expert multidisciplinary review; in this study, this means review by the research team of clinical geneticists, bioinformaticians and disease-area specialists, rather than an NHS clinical genomic multidisciplinary team (MDT) meeting.

### GenePy-phenotype correlation assessment

We then evaluated whether a proband’s phenotype was consistent with the phenotype expected for the gene in which they held a top-10 ranking (Figure 1, Step 2). Concordance was considered likely positive if the gene was classified as a ‘green’ (high-confidence, evidence level ≥3) gene by the PanelApp panel applied to that patient (https://panelapp.genomicsengland.co.uk)[4]. These genes were then further evaluated against OMIM[5] and the G2P database[23], and were considered concordant with the proband’s phenotype if either of the following applied: (a) the gene was associated with the patient’s clinical diagnosis; or (b) the gene’s known phenotypic spectrum in the HPO or G2P databases fully or partially matched the patient’s recorded HPO manifestations (Figure 1)[23, 24]. A gene was deemed to have a positive GenePy-phenotype correlation if it was concordant with the patient’s phenotype and the patient’s GenePy score for that gene ranked among the top 10 in the ∼78,000-participant cohort.

Before searching for the causal variant within this gene, its disease mechanism of the gene was first characterised. The mode of inheritance (recessive, dominant, X-linked, or imprinting-dependent) was identified from OMIM[5], the G2P panel[23], and PanelApp[4], in that order of precedence. Next, the mechanism of pathogenicity*, i.e.* loss-of-function (LoF), gain-of-function (GoF), or dominant-negative, was determined by cross-referencing known pathogenic variants in ClinVar (Version September 2025) and HGMD Pro (Version 2023.2)[25, 26], and a gene was assigned a LoF mechanism if its known LoF variants were classified as pathogenic for the phenotype in question.

### Variant-level classification: co-segregation, mechanism and ACMG/AMP evidence

Variants within these genes were profiled in the proband and available family members (Figure 1, Step 3), and their clinical pathogenicity was curated following the ACMG/AMP 2015 guidelines and ClinGen Sequence Variant Interpretation (SVI) recommendations on functional evidence, computational predictors, co-segregation and absence/rarity in population databases[8, 9, 27, 28]. Genotype-phenotype co-segregation was assessed in each pedigree according to the gene’s mode of inheritance, and only variants that co-segregated with the phenotype and had a maximum allele frequency <0.05 across all genetic ancestry groups in gnomAD v4.1 were retained for further diagnostic evaluation[9, 29].

We then examined the pathogenicity prediction of variants whereby known pathogenic variants were first identified from HGMD Pro (2023; disease-causing mutations [DM] only) or ClinVar (2025). LoF variants were called with LOFTEE, excluding those predicted to escape nonsense-mediated decay (NMD) [29, 30]. Pathogenic Very Strong 1 (PVS1) was applied to high-confidence LoF variants meeting at least one of the following criteria: (i) the gene’s established disease mechanism is LoF, as recorded in the G2P database; or (ii) a pathogenic LoF variant has been previously reported in HGMD Pro or ClinVar in the context of the same disease diagnosis as the proband[8]. For genes with an established GoF disease mechanism, GoF effects were predicted using a machine-learning method trained on known GoF variants [31], and only variants with a GoF prediction confidence score ≥0.6 and a REVEL score ≥0.773 were retained and assigned PP3_strong or PP3_moderate according to their REVEL score. For all missense variants, including the GoF variants, PP3 was applied at the strength levels calibrated by Pejaver *et al.*[28], whereby PP3_strong was applied for a REVEL score ≥0.932 and PP3_moderate for a score of 0.773-0.932[32].

### Comparison with the Exomiser ranking

Because our workflow already incorporated Genomics England’s tiered diagnostic protocol through the applied PanelApp panels, we assessed whether GenePy-prioritised genes would also have been reached by Exomiser, the second prioritisation pipeline applied to 100KGP rare disease cases[33, 34]. Exomiser ranks the variants of each proband by a combined variant and phenotype score for each mode of inheritance[33]. For each proband, we assigned the GenePy-prioritised gene the best (lowest) Exomiser rank of any of its variants across modes of inheritance. Genes ranked within the top five, the threshold evaluated in the 100KGP pilot [2, 6] were considered reachable by routine Exomiser review and the top ten, the convention in recent benchmarking [34], served as a sensitivity threshold in the comparison with this pipeline.

### Curating the inferred diagnosis

For each carrier, the pathogenic variant and its host gene were used to infer the most likely genetic explanation for their presentation, referred to hereafter as the inferred diagnosis. Where specific variants were reported as pathogenic in ClinVar (September 2025) or HGMD-Pro (2023), the inferred diagnosis was taken as the disease(s) associated with the *variant* in those databases[25, 26]. Where variants were not already reported in these databases but met ACMG/AMP criteria for pathogenic or likely pathogenic[9], the inferred diagnosis was taken as the disease associated with the variant’s host gene, provided that the carrier’s genotype and the variant’s functional consequence were consistent with the known pathogenic mechanism of that disease. Gene-disease associations and phenotypes were curated from OMIM, and pathogenic mechanisms from ClinGen and the G2P database [5, 23, 35]. When multiple diseases mapped to a gene or variant, the disease whose HPO terms showed the greatest overlap with the proband’s HPO terms was retained as the inferred diagnosis, thereby prioritising the most specific and clinically relevant option[24].

The referred disease of each proband, *i.e.,* the normalised specific disease curated from the proband’s phenotype[13], was then compared with the inferred diagnosis. Pairs were classified as concordant when they denoted the same clinical entity, by UMLS synonymy or by word-level matching after removal of generic terms; partially concordant when one disease was an ancestor or descendant of the other in the MONDO ontology, their HPO annotations overlapped, or a system-level referral encompassed the inferred diagnosis; and otherwise discordant, where the genomic finding reclassified the working clinical diagnosis (Supplementary Methods).

### Use of large language models

During the preparation of this work the authors used AI to proof-read. After this, the authors take full responsibility for the content of the publication.

## RESULTS

### Genome-wide application of GenePy

GenePy scores were computed for all 26,402 GENCODE v46 genes across 78,216 participants from 34,075 families in the 100,000 Genomes Project (Figure 1)[6, 13, 19]. In total, 28,903 of the 34,075 probands (84.8%) ranked in the cohort-wide top 10 for at least one gene, with a median of 4 highest ranked genes per proband, which formed the basis of the subsequent diagnostic process. Across all probands, 20,782 (71.9%) had a negative diagnostic report, 1,726 (6.0%) had unknown diagnostic status, 624 (2.2%) were partially solved and 414 (1.4%) had no recorded status. A total of 5,357 (18.5%) had a confirmed genetic diagnosis.

### GenePy-phenotype correlation against confirmed diagnoses

The solved cases provided a benchmark for whether GenePy ranking alone could nominate the causative gene. Of the 5,357 probands with a confirmed diagnosis, 4,912 had their diagnostic variants documented in LabKey (November 2024 release)[6], and 4,302 of these variants lay within the regions covered by the GenePy pipeline, *i.e.* the consensus coding sequence(CCDS) of nuclear GENCODE genes, plus 25 bp flanking sequence of CCDS. In 1,372 of these 4,302 benchmark cases (31.9%), the known diagnostic variant fell within a gene for which the proband ranked in the top 10 of GenePy score in the cohort, demonstrating the ability of GenePy to nominate the causative gene at scale, without prior knowledge of the diagnosis.

We then reviewed the concordance of a proband’s top 10 genes, as ranked on the gene’s GenePy score, with their phenotype. As defined in Figure 1, the process integrated the tier-based diagnostic pipeline of Genomics England with further gene-phenotype mapping via HPO terms[6, 24]. Across the 28,903 probands, we identified 6,476 GenePy-phenotype correlations in 4,775 cases, with 1,171 having more than one genes correlated with the phenotype, and 1,477 probands having been solved. Furthermore, 1,431 of the solved cases had recorded diagnostic variants, and 1,148 (80.2%) of these, the confirmed diagnostic variant lay within a gene identified by GenePy-phenotype correlation. In the remaining 283 cases (19.8%), the gene carrying the reported diagnostic variant was not the gene with a positive GenePy-phenotype correlation, which included 46 cases whose diagnostic variant lay outside the regions GenePy covers, and 237 where the variant was covered but the proband’s score for that gene did not reach the top 10 in the cohort.

After excluding probands with confirmed (n=5,357) or potentially confirmed (n=1,813; candidate variants under review) diagnostic variants, 21,733 unsolved probands with at least one top-10 GenePy score remained. Of these, 2,896 (13.3%) had a top-10 score in a green gene belonging to the PanelApp panel applied to that proband[4], leaving 2,548 probands when we restricted it further to genes whose associated HPO terms overlapped the proband’s HPO record. The 2,548 cases were deemed as carrying positive GenePy-phenotype correlations (Figure 1)[24]. In this step, screening based on the applied PanelApp panel maintained consistency of our approach with the tiered diagnostic workflow used by Genomics England and rendered the candidate diagnostic variants identified using GenePy directly actionable[6] and also facilitate the downstream benmarking with the other diagnostic pipeline, Exomiser, used by the 100KGP cohort[33]. This restriction did cost genes outside the applied panel, and genes with no established disease association, being neglected for now[36].

### Variant-level classification and diagnostic yield

Amongst the 2,548 probands with a positive GenePy-phenotype correlation, we extracted the variants underlying the elevated GenePy score and identified 505 probands carrying at least one known pathogenic variant as defined by HGMD Pro (DM) or ClinVar[25, 26]; 7 probands harboured a variant resulting in an identical amino acid change to a known pathogenic variant; 557 carried at least one high-confidence LoF variant[29]; 78 carried at least one predicted GoF variant (GoF prediction confidence ≥0.6 and REVEL ≥0.773)[31, 32]; 142 had at least one variant with strong computational evidence of pathogenicity (PP3_strong; REVEL ≥0.932); and 510 had at least one variant with moderate computational evidence (PP3_moderate; 0.773 ≤ REVEL<0.932)[28, 32]. These pathogenicity categories are not mutually exclusive, as probands meeting more than one criterion were evaluated sequentially following the priority of known pathogenic variant, LoF and GoF variant, PP3_strong, and then PP3_moderate supporting evidence. These pathogenicity predictions, together with evidence of phenotype co-segregation, population frequency, and the mode of inheritance and mechanism of disease (Figure 1), were then combined under the ACMG/AMP classification framework to identify pathogenic or likely pathogenic (P/LP) variants for diagnostic evaluation (Figure 2; Supplementary Table 1)[8, 9, 27, 28].

**Figure 2.**
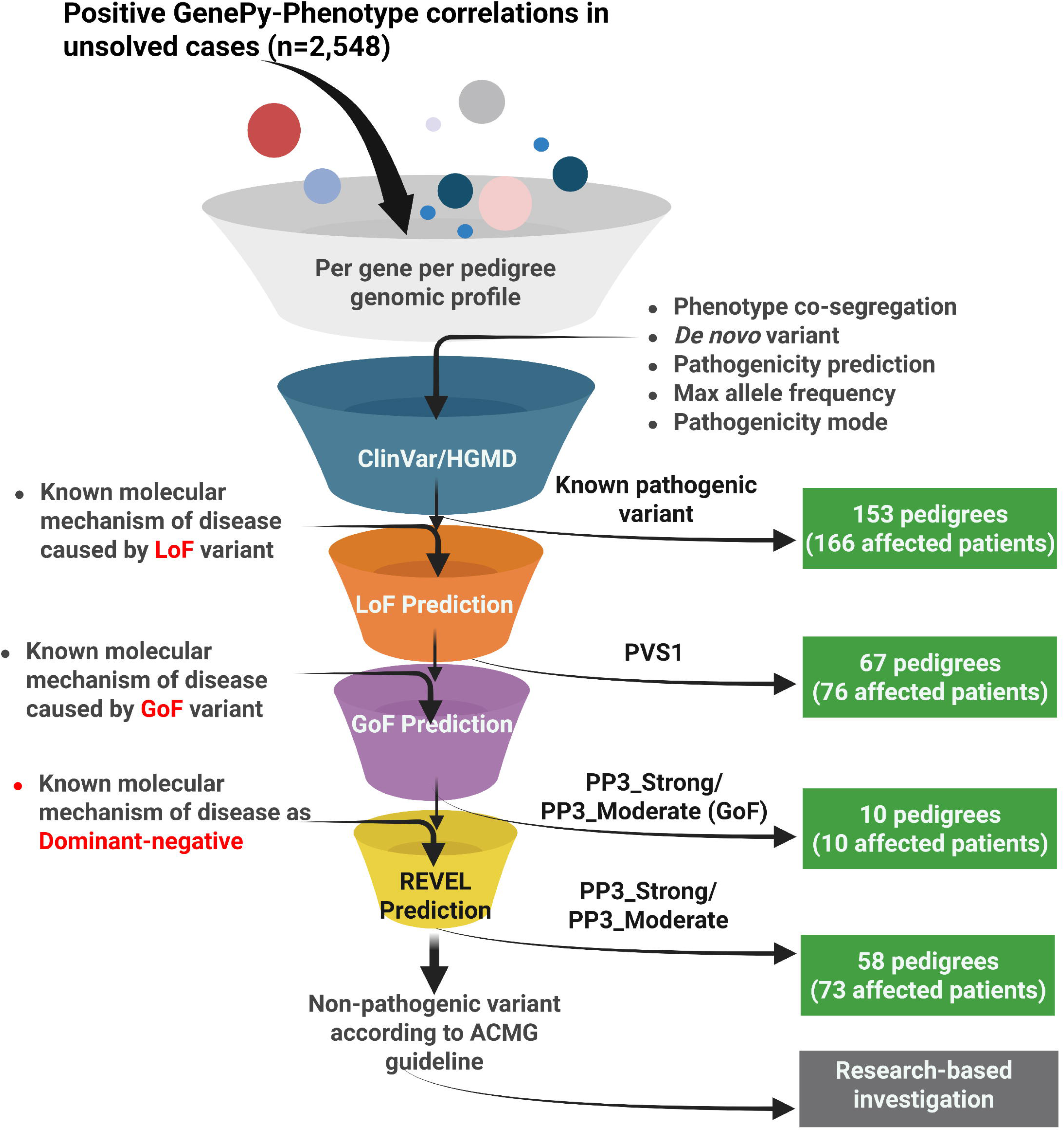
Variant-level classification workflow and case numbers at each stage. Flowchart of the variant prioritisation and classification workflow following ACMG/AMP guidelines, corresponding to Steps 2 and 3 of Figure 1 (individual patient and pedigree levels). Numbers at each stage are shown. LoF: Loss-of-Function; GoF: Gain-of-Function; PP3: ACMG/AMP computational evidence criterion.

This approach identified 288 families, involving 325 affected individuals (Figure 2), carrying 318 P/LP variants[37] (Supplementary table S1). One-hundred and sixty-seven cases (58.0%) had the diagnostic gene ranked within Exomiser’s top five candidates for that proband, 192 (66.7%) within the top ten, and 47(16.3%) ranked beyond the top 10, leaving 59 genes identified by GenePy not covered or ranked by Exomiser at all (Table 1). We then dissected the ranking to Exomiser’s two metrics, the variant score and the gene-phenotype score, both of which scaled between 0 to 1. Exomiser variant scores were uniformly high across rank bands (median of 0.99), whereas gene-phenotype scores declined from a median of 0.68 for genes ranked in the top five to 0.50 for those ranked below the tenth candidate (Kruskal-Wallis *p*<2.2×10 ¹). The two approaches therefore agreed at the variant level, and diagnoses missed by routine Exomiser review reflected weaker phenotype similarity rather than weaker variant evidence. This was expected as GenePy prioritises genes by their pathogenic variant burden and uses phenotype only as a binary filter, accepting any full or partial gene-phenotype match. Exomiser instead weights the strength of the phenotype match in its ranking[33].

**Table 1.** Exomiser rank of GenePy-prioritised potential diagnostic genes for the 288 cases.

| **Exomiser rank of GenePy-prioritised gene** | **Count of cases(%)** | **Exomiser gene–phenotype score, median (IQR)** | **Exomiser variant score, median (IQR)** |
|---|---|---|---|
| Ranks 1–5 | 167 (58.0%) | 0.684 (0.522–0.774) | 0.999 (0.996–1.000) |
| Ranks 6–10 | 25 (8.7%) | 0.502 (0.500–0.547) | 0.998 (0.952–1.000) |
| Rank >10 | 47 (16.3%) | 0.500 (0.293–0.519) | 0.999 (0.726–1.000) |
| Not ranked by Exomiser | 49 (17.0%) | — | — |

IQR: interquartile range

All variants, including 4 pairs of compound heterozygous variants, underwent and passed visual scrutiny of read alignments in IGV[37]. As presented in supplementary Table S1, all variant descriptions were checked with VariantValidator[38]. All the variants are pending review by the attending clinicians of patients.

### Inferred *vs* referred diagnosis

In total, 288 families carried a pathogenic or likely pathogenic variant yielding a potential molecular diagnosis, and each was compared with the referral indication (Figure 3; Supplementary Table 1). Of these, 153 (53.1%) were assigned at the variant level from ClinVar or HGMD-Pro and 135 (46.9%) at the gene level. Overall, the molecular diagnosis was concordant with the referred disease in 82 families (28.5%), partially concordant in 129 (44.8%) and distinct in 77 (26.7%). Concordance did not differ significantly by level of evidence, as variant-level diagnoses were concordant in 47 of 153 cases (30.7%) and gene-level diagnoses in 35 of 135 (25.9%). Among neurological and neurodevelopmental referrals (n=146; Figure 3a), gene-level diagnoses were as often concordant as variant-level ones (28 of 81, 34.6%, vs 24 of 65, 36.9%) and were less often distinct (17.3% versus 26.2%). Among the other referral indications (n=142; Figure 3b), gene-level diagnoses were less often concordant (7 of 54, 13.0%, vs 23 of 88, 26.1%) and more often distinct (48.1% versus 22.7%), although this difference also did not reach significance (Fisher’s exact *p*= 0.09).

**Figure 3.**
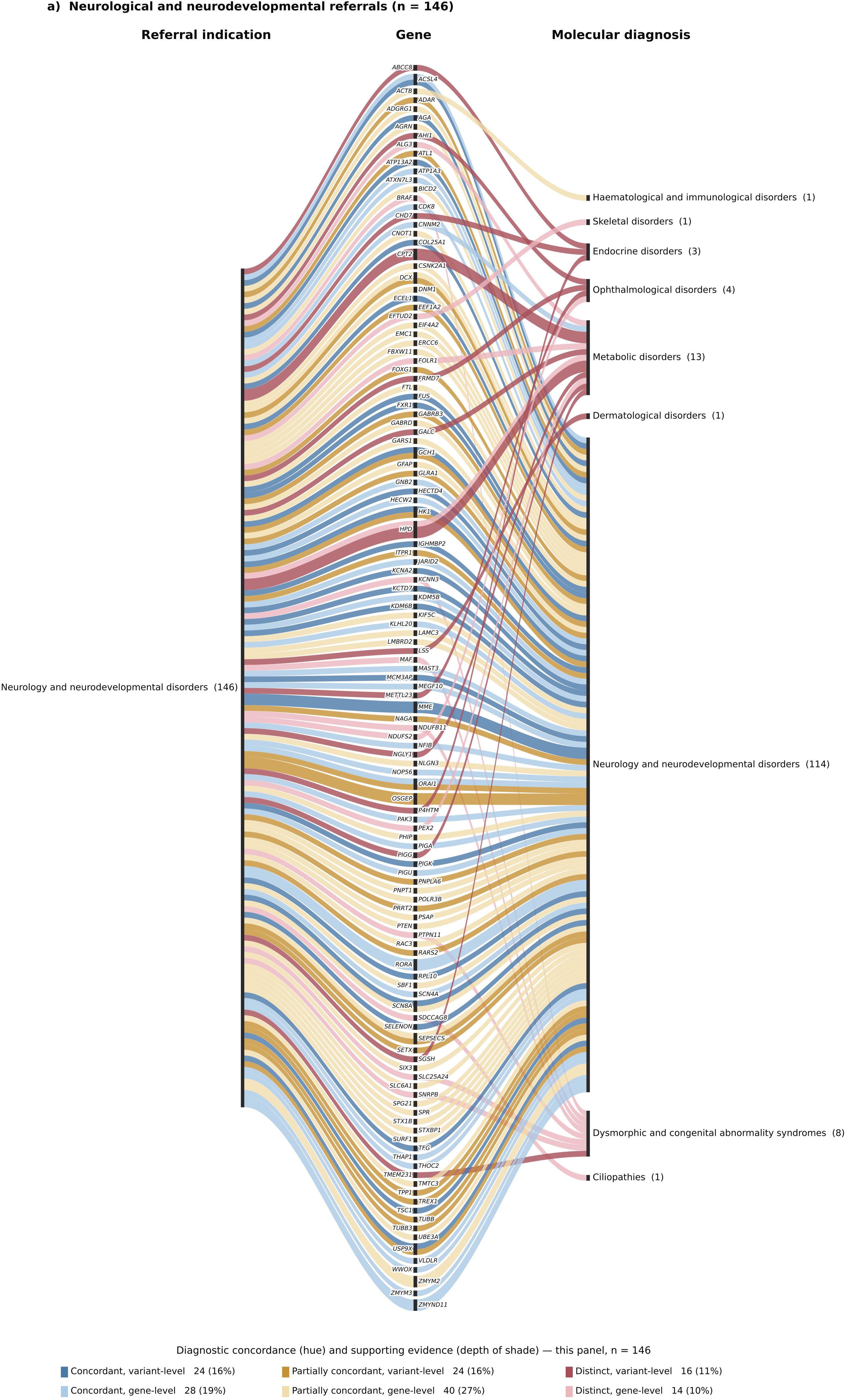
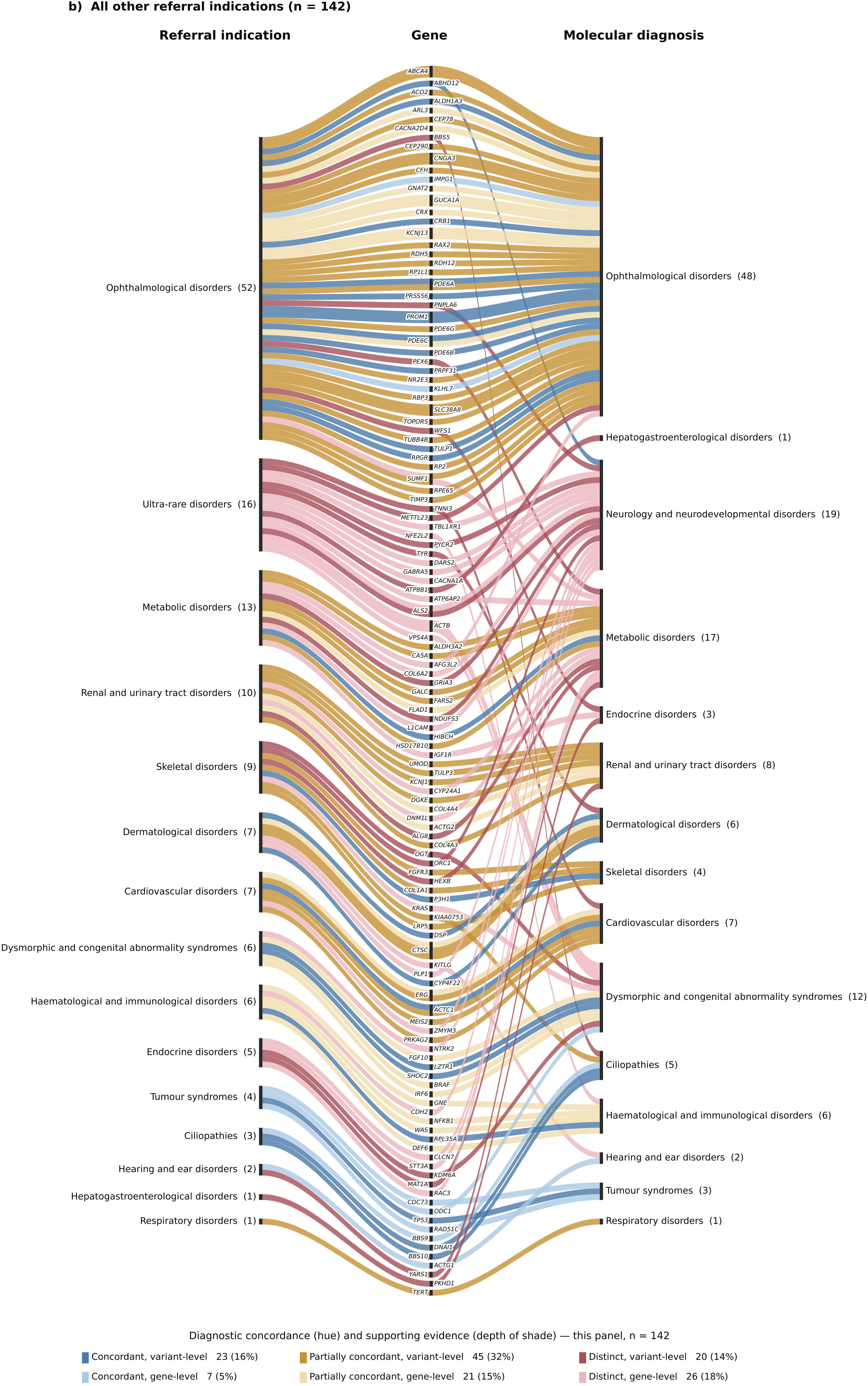
Alluvial diagram of referral indications, genes, and inferred diagnoses (n=288). Each ribbon represents one carrier, flowing from the disease group of the referral indication (left) through the gene harbouring the potentially causal variant (centre) to the disease group of the inferred diagnosis (right). Ribbon hue indicates disease-level concordance (blue, concordant; gold, partially concordant; red, distinct) and depth of shade the level of supporting evidence (dark, variant-level; light, gene-level). (**a**) Neurological and neurodevelopmental referrals (n=146). (**b**) All other referral indications (n=142). Node labels give the number of cases per disease group. The 11 cases without an assignable inferred diagnosis are not shown.

Most distinct diagnoses arose from referrals that were broad or unassigned, rather than from findings unrelated to the presenting phenotype. The 16 families referred under ultra-rare or undescribed disorders, which carry no disease-group assignment, were classified as distinct (Figure 3b), and half resolved to neurological or neurodevelopmental diagnoses (n=8). Ten of the 16 (87.5%) inferred genetic diagnosis in this group relied on the gene-based disease association. Of the 146 neurological and neurodevelopmental referrals, 30 (20.5%) received a distinct molecular diagnosis, almost all arising from broad indications such as intellectual disability (n=21) or epilepsy plus other features (n=6), most were neurometabolic disorders (n= 12) or multisystem syndromes in which neurodevelopmental impairment is an established feature (n=13). Distinct referral and inferred genetic diagnosis can also stem from a clinical sequalae, in case ID261 for example, with inferred diagnosis of carnitine palmitoyl transferase II deficiency based on *CPT2* gene (supplementary Table S1)[39], was classified as distinct from a referral for rhabdomyolysis and muscle disorders because the two diseases share no informative term and fall in different disease groups: metabolic vs neuromuscular. From this perspective, our concordance analysis evaluates not the accuracy but the resolution of diagnosis, that is, the extent to which a molecular diagnosis refines a broad referral indication into a specific disease entity. By this measure, gene-based diagnoses identified through the GenePy pipeline performed comparably to known variant-based diagnoses.

## DISCUSSION

We presented a systematic framework for diagnostic uplift in 100,000 Genomes Project, with identification of 288 cases with pathogenic or likely pathogenic potential diagnoses. These cases had already passed through existing clinical analysis pipelines without resolution, indicating that the gene-first framework captures signals not detected by conventional approaches. By combining gene prioritisation on pathogenic variant burden (GenePy), GenePy-phenotype correlation and variant classification, it provided a scalable model for ongoing diagnostic re-analysis in line with clinical guidelines[9].

The identification of the 288 potential diagnostic cases relied on the tiered diagnostic workflow used by Genomics England, so that the candidate variants we report can be directly actionable [4, 6]. Once GenePy had identified a proband’s top-ranked genes in the cohort, we followed the tiered diagnostic protocol and retained only genes on the PanelApp panel applied to that proband. The restriction introduced an ascertainment bias towards recognised disease genes, a trade-off that made the findings clinically translatable and ready for expert multidisciplinary review. The 288 cases as the outcome of the latter process then also provided a means to evaluate the performance of the GenePy-based diagnostic pipeline, beyond the clinical benefit.

The gene-first framework was designed to reduce reliance on phenotype as the entry point to diagnosis. Most monogenic disorders present in childhood, when early diagnosis matters most but symptoms are still emerging and referral phenotypes are often incomplete or non-specific. Moreover, incomplete phenotype records and incomplete gene-phenotype knowledge at the stage of bioinformatics analysis are the norm rather than the exception. Positioning phenotype and the gene-phenotype match first in the pipeline of genome-wide screening of causal variant carries risk of missed phenotype and missed gene-phenotype link. GenePy therefore assigns candidate genes to each proband from genotype alone, and gene-phenotype matching follows as a filter, which also allows straightforward reanalysis as new features emerge.

Within each gene, GenePy aggregates all variants with a CADD PHRED score ≥20, drawing on CADD’s high sensitivity for pathogenic variation[20]. When a gene carries several qualifying variants, its score rises, and so does the likelihood that one of them is causal, which moves that individual up the ranking within the cohort. These design choices explain how GenePy complements Exomiser, the patient-centred prioritisation tool applied in the 100,000 Genomes Project. Two thirds of the potential diagnoses identified by GenePy (195 of 292) involved a gene within Exomiser’s top ten candidates, and wherever Exomiser ranked the gene, it prioritised the same variant. This agreement at the variant level is reassuring, as both approaches follow clinical diagnostic guidelines, although the perfect concordance may also reflect limited flexibility in how variant function is interpreted. Ninety-six potential diagnostic cases would not have been reached by routine Exomiser review with Exomiser rank beyond top 10[33]. The difference of these 97 cases lay in phenotype matching as the Exomiser gene-phenotype scores fell from a median of 0.68 for genes in the top five to 0.50 for those below tenth (Table 1). This was expected as Exomiser weights the strength of the gene-phenotype match in its ranking, whereas GenePy accepts any full or partial match to a core phenotype as long as the pathogenicity burden rank in cohort is within the top 10.

Variant pathogenicity classification was the largest point of attrition. Of the 2,548 probands with a GenePy-phenotype correlation, only 288 retained a pathogenic or likely pathogenic finding, and most of the remaining 2,260 carried variants of uncertain significance. Our findings demonstrate that evaluating host-gene architecture was essential to resolving diagnostic blind spots, accounting for nearly half of the 288 potential diagnostic cases. Driven by novel pathogenic or likely pathogenic variants where the causative disease was inferred through the host gene rather than an existing catalogue, these gene-based outcomes these gene-based diagnoses were concordant with the referral about as often as variant-level ones (25.9% vs 30.7%), despite that gene-level assignments inherently carry greater interpretive uncertainty and remain subject to further clinical review. Gene-based diagnoses also are heavily concentrated in atypical or unresolved presentations where initial referral labels carried minimal information. This supports the value of this gene-led framework of diagnosis given the high prevalence of VUSs[7]. A patient’s GenePy scores could also guide candidate gene selection in variant reanalysis and serve as an additional marker at initial diagnostic assessment.

In the GenePy pipeline, we limited clinical review to the ten highest-scoring individuals for each gene to be pragmatic, which left a median of four candidate genes per proband, comparable to other approaches like Exomiser limiting 3 or 5 genes per proband for clinical review[6]. In the benchmark with known diagnoses, 237 solved probands carried their diagnostic variant in a covered gene that ranked below their own top 10, suggesting the compromised sensitivity in the seek for feasibility. Future work should optimise this cut-off through simulations that vary cohort features, including cohort size, ancestry composition and disease groups, and gene features of length, constraint and background variation.

This analysis also had prompted the need of updates of the GenePy score. First, 46 of the benchmark diagnostic variants lay outside the coding and splice regions covered by the score, which motivates us to extend GenePy beyond coding sequence. Second, current GenePy took allele frequencies from gnomAD non-Finnish Europeans, reflecting the predominantly European ancestry of the 100KGP cohort and the depth of that reference. Variants that are rare in non-Finnish Europeans but common in other ancestry groups therefore receive inflated scores. To address this, an updated GenePy pipeline using the maximum filtered allele frequency across gnomAD genetic ancestry groups is under test for the recent Genomics England rare disease cohort.

Finally, the framework is transferable. The GenePy matrix and automated GenePy-phenotype correlation can be applied to any cohort with genome-wide variant data and structured phenotypes, and each step, from a standard variant call format (VCF) file to HPO-based phenotype matching and ACMG/AMP classification, fits existing clinical genomics infrastructure. Expert multidisciplinary review remains integral rather than a final check, because automated prioritisation is vulnerable to incomplete phenotyping, variable gene-disease evidence and variants at classification boundaries. Because the GenePy matrix is gene-agnostic, applying the same ranking to genes outside curated panels, for example those with recurrent high-scoring probands sharing HPO terms, could recover further diagnoses and support novel disease-gene discovery.

## DATA AVAILABILITY

Data from the 100,000 Genomes Project are available to approved researchers through the Genomics England Research Environment (https://www.genomicsengland.co.uk/research). Individual-level data cannot be shared publicly to protect participant privacy; requests for access should be made to Genomics England[13]. GenePy pipeline code: https://github.com/UoS-HGIG/Genepy_GEL_V2

## ACKNOWLEDGMENTS

We gratefully acknowledge the participants of the National Genomic Research Library (NGRL), whose contributions made this research possible. Secure access to the NGRL under project ID 1055 was provided by Genomics England, which delivers the NGRL in partnership with NHS England, and is wholly owned by the UK Department of Health and Social Care. The NGRL contains participants’ health data collected by the NHS as part of their care, along with samples and data from their participation in research, for which fully informed consent has been obtained. This includes genomic and clinical data provided through the NHS Genomic Medicine Service, as well as data obtained through research studies, including the 100,000 Genomes Project and the Generation Study, both of which are delivered in partnership with the NHS, and from other research cohorts involving external collaborators. This research was made possible with support from the Genomics AI Network of Excellence (GAINS), the Genomics England bioinformatics team, the clinical research interface team, and the Lifebit team.

## AUTHOR CONTRIBUTIONS

Conceptualization: G.C., S.E.; Data curation: G.C., J.T., J.G., M.M.; Formal analysis: G.C.; Funding acquisition: S.E.; Investigation: G.C.; Methodology: G.C., S.E.; Project administration: S.E.; Software: G.C., I.N.; Supervision: S.E.; Validation: M.H., J.J.A., L.W., J.G., J.T., S.E.; Visualization: G.C.; Writing-original draft: G.C.; Writing-review & editing: all authors.

## ETHICAL APPROVAL

The 100,000 Genomes Project was approved by the East of England, Cambridge South Research Ethics Committee (REC reference 14/EE/1112). All participants provided written informed consent for their data to be used in research. Data were de-identified and analysed within the secure Genomics England Research Environment.

